# Enzymatic versus Surgical Debridement in Burns: Impact on Post-Discharge Rehabilitation Needs. A Retrospective Cohort Study

**DOI:** 10.64898/2026.12.03.26369612

**Authors:** Davide Dalla Costa, Patrizia Sgabussi, Vincenzo Morello, Michele Nichelatti, Antonella Citterio

**Author notes:** Specialist Rehabilitation Unit, ASST Lecco (Lecco Territorial Health Authority), Lecco, Italy. **Corresponding author:** Davide Dalla Costa, MD, Specialist Rehabilitation Unit, ASST Lecco, Lecco, Italy. **E-mail addresses of co-authors:** (P.S.); (V.M.); (M.N.); (A.C.).

## Abstract

Acute burn wound management may influence the rehabilitation pathway. This single-center retrospective cohort study compared post-discharge rehabilitation needs after bromelain-based enzymatic debridement (NexoBrid, NXB) versus standard surgical debridement (SOC). Of 180 screened adults with deep partial- or full-thickness burns, 74 were included (NXB, *n* = 44; SOC, *n* = 30). Treatment allocation was not randomized, and all patients followed a standardized rehabilitation protocol. The primary endpoint was the need for post-discharge rehabilitation. Secondary endpoints over 12 months included wound outcomes, rehabilitation duration, scar quality (Vancouver Scar Scale; POSAS), burn-specific physical function (BSHS-B physical items), pressure garment type and secondary reconstructive surgery. Post-discharge rehabilitation was required by fewer NXB than SOC patients (36.4% vs. 73.3%; *p* = 0.002), and NXB remained associated with lower odds of rehabilitation after adjustment for burn depth (OR 0.18, 95% CI 0.06-0.57). NXB patients required autografting less often (40.9% vs. 66.7%), had smaller autografted areas and underwent fewer secondary scar procedures (6.8% vs. 33.3%). Scar quality and physical function improved in both groups and were comparable at 12 months. Overall, enzymatic debridement was associated with a reduced need for post-discharge rehabilitation and a lower surgical burden, with long-term scar and functional outcomes comparable to standard care.

## 1. Introduction

Recent advances in acute burn care have significantly reduced mortality, resulting in an increasing number of burn survivors requiring specialized rehabilitation to achieve optimal long-term outcomes. Burn injuries frequently lead to hypertrophic and deforming scars associated with functional impairment, aesthetic concerns, pain, and psychosocial difficulties, all of which may substantially affect quality of life (QoL) and reintegration into the community. Successful rehabilitation often requires prolonged patient adherence to demanding treatment programs, including scar management interventions and therapeutic exercises [1–3]. Optimal recovery relies on effective collaboration between acute-care professionals, including burn surgeons, nurses, and paramedical staff, and rehabilitation specialists, such as Physical and Rehabilitation Medicine (PRM) physicians, physiotherapists, and occupational therapists [1,4,5]. The objectives of rehabilitation are to maximize motor function, restore independence in activities of daily living (ADL), prevent contractures, and achieve the best possible cosmetic outcome. Several factors may affect the achievement of these aims, including burn extent and depth, edema, wound-healing strategies adopted during the acute phase, the development of hypertrophic scarring, pain, neuropathy, and adherence to treatment recommendations [3,6]. Consequently, the choice of acute wound treatment directly affects subsequent rehabilitation needs and long-term functional outcomes. Tangential excisional debridement followed by autografting has traditionally represented the standard of care (SOC) for deep burns [7,8]. However, surgical debridement is inherently non-selective and may result in the removal of viable dermal tissue together with necrotic eschar. Preservation of viable dermis is recognized as an important determinant of wound healing, scar quality, and long-term functional recovery [7–10]. NexoBrid^®^ (MediWound Ltd., Yavne, Israel) is a bromelain-based enzymatic debridement agent that selectively removes burn eschar through a single topical application [9]. In deep partial-thickness and full-thickness burns, the use of NexoBrid^®^ has been associated with faster eschar removal, preservation of viable dermal tissue, and a reduced surgical burden. In selected cases, it enables the avoidance of skin grafting through spontaneous re-epithelialization of the preserved dermal bed, while also treating or preventing elevated compartment or interstitial pressures [9,11–14]. This treatment approach, commonly referred to as the Minimally Invasive Modality (MIM), aims to reduce surgical intervention while promoting wound healing through dermal preservation [15].

Although the effects of bromelain-based enzymatic debridement on wound healing, dermal preservation and surgical requirements have been extensively investigated, its potential influence on post-discharge rehabilitation needs and patient-centered outcomes has not been adequately explored. In particular, it remains unclear whether preservation of viable dermis during the acute phase translates into reduced rehabilitation requirements and improved long-term recovery. Therefore, the primary aim of this study was to compare the need for post-discharge rehabilitation in burn patients treated with bromelain-based enzymatic debridement versus standard surgical debridement. Secondary aims were to compare wound management outcomes, rehabilitation duration, scar quality, pressure garment requirements, and burn-specific physical function. The need for secondary reconstructive surgery during the first year after injury was analyzed as an exploratory outcome.

## 2. Materials and Methods

### 2.1. Study Design

This was a retrospective comparative cohort study, reported according to the STROBE guidelines. The study was notified as a retrospective, single-center observational study to the Ethics Committee Milano Area 3 (ASST Grande Ospedale Metropolitano Niguarda, Milan, Italy), which acknowledged it without objection in its session of 30 May 2019 (communication dated 12 July 2019). The study analyzed anonymized data collected during routine clinical care, with no additional intervention, and was conducted in accordance with the Declaration of Helsinki. All patients gave written informed consent to the treatment received; specific consent for this retrospective analysis of anonymized routine clinical data was waived (see Informed Consent Statement).

### 2.2. Patient Selection

The institutional database was searched retrospectively to identify all patients with deep partial-thickness (deep dermal) or full-thickness thermal burns admitted to our Burn Unit between October 2015 and January 2017. Eligibility was determined according to the inclusion and exclusion criteria listed in Table 1. All eligible patients admitted during the study period were included; no formal sample size calculation was performed.

**Table 1.** Inclusion and exclusion criteria.

| **Inclusion criteria** | **Exclusion criteria** |
|---|---|
| 1. Age ≥ 18 years | 1. Full-thickness burns > 15% TBSA |
| 2. Deep partial-thickness or full-thickness thermal burns caused by flame or contact, involving one or more anatomical regions (upper/lower limbs, trunk, neck) | 2. Superficial partial-thickness burns only |
| 3. Burn wounds clinically judged to require debridement,<br>either surgical (SOC) or enzymatic (NXB) | 3. Electrical, chemical or scald burns |
| 4. Admission within 72 h of injury | 4. Isolated facial or genital burns |
| 5. Burn area > 0.5% TBSA | 5. Pregnancy or lactation |
| 6. Written informed consent to treatment | 6. Known allergy or hypersensitivity to pineapple, papaya, bromelain or papain |
|  | 7. Pre-existing skin changes due to chronic corticosteroid therapy; coagulopathy |

TBSA: total body surface area; SOC: standard of care; NXB: enzymatic debridement with NexoBrid®.

The selection process is shown in the flow diagram (Figure 1).

**Figure 1.**
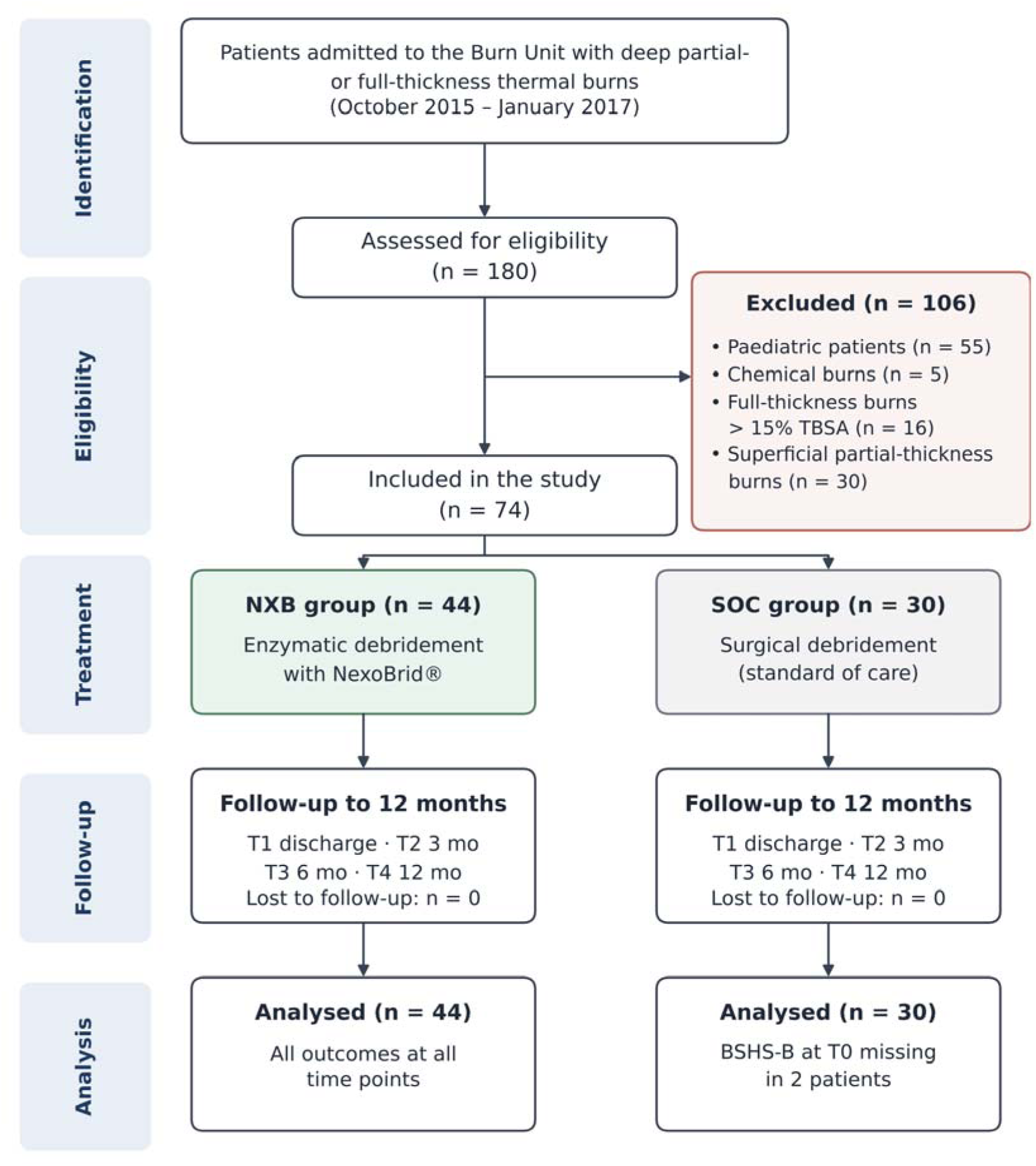
Flow diagram of patient selection, treatment groups and follow-up. NXB: enzymatic debridement with NexoBrid^®^; SOC: standard of care (surgical debridement); TBSA: total body surface area; BSHS-B: Burn Specific Health Scale–Brief.

One patient with superficial partial-thickness burns was included by clinical decision, as the burns involved functionally sensitive areas of the upper and lower limbs; a sensitivity analysis excluding this patient was performed (Section 2.6).

Treatment allocation was not randomized. The debridement modality (SOC or NXB) was chosen at admission by the attending burn surgeon, according to clinical judgement and personal experience, without predefined allocation criteria. Patients were therefore assigned to two non-randomized treatment groups: the SOC group and the NXB group. Baseline differences between groups were assessed (Table 2) and accounted for in the multivariable analysis (Section 2.6).

**Table 2.** Baseline patient and burn characteristics.

| **Characteristic** | **SOC (*n* = 30)** | **NXB (*n* = 44)** | **p-value** |
|---|---|---|---|
| Female sex, *n* (%) | 12 (40.0) | 14 (31.8) | 0.620<sup>a</sup> |
| Age, years, mean ± SD | 44.1 ± 16.8 | 52.6 ± 17.5 | 0.038<sup>b</sup> |
| TBSA, %, median (IQR) [range] | 12 (10–20) [7–45] | 15 (10–15) [7–45] | 0.758<sup>c</sup> |
| Burn depth, *n* (%) |  |  | 0.041<sup>d</sup> |
| Superficial dermal (2nd degree) | 1 (3.3) | 0 (0) |  |
| Mixed superficial/deep dermal | 2 (6.7) | 0 (0) |  |
| Deep partial thickness (deep 2nd degree) | 11 (36.7) | 25 (56.8) |  |
| Mixed deep partial/full thickness (2nd–3rd degree) | 15 (50.0) | 19 (43.2) |  |
| Full thickness (3rd degree) | 1 (3.3) | 0 (0) |  |

SOC: standard of care; NXB: enzymatic debridement with NexoBrid®; TBSA: total body surface area; IQR: interquartile range. <sup>a</sup> Fisher’s exact test; <sup>b</sup> Welch’s t-test; <sup>c</sup> Mann–Whitney U test; <sup>d</sup> Fisher–Freeman–Halton exact test (Monte Carlo, 20,000 permutations).

### 2.3. Burn Wound Management

#### 2.3.1. Debridement Protocol

Pre- and post-debridement wound preparation was identical in both groups. On admission, wounds were mechanically cleansed, rinsed and soaked with sterile isotonic 0.9% sodium chloride solution. Individualized analgesia was administered to all patients.

- **SOC group:** surgical debridement was performed on post-injury day 3 or 4 by tangential escharectomy, minor excisional debridement or dermabrasion. While awaiting surgery, dressings were changed every 24–48 h using paraffin gauze combined with topical antimicrobial agents to prevent bacterial colonization beyond the first 72 h: gentamicin/betamethasone ointment (Gentalyn Beta^®^; MSD Italia S.r.l., Rome, Italy) or 1% silver sulfadiazine cream (Sofargen^®^; SOFAR S.p.A., Milan, Italy).
- **NXB group:** selective enzymatic debridement with NexoBrid^®^ (MediWound Ltd., Yavne, Israel) was started within 72 h of admission, on a maximum area of 15% TBSA per session. A 2–3 cm adhesive paraffin-gauze barrier was placed around the target area to prevent leakage onto healthy skin. NexoBrid^®^ powder (2 g) was mixed with its gel vehicle (20 g) per 1% TBSA and applied to the wound in a uniform 1.5–3 mm layer, covered with an occlusive sterile film and a stabilizing compression bandage. After 4 h, the dissolved eschar was removed with a sterile blunt instrument and the wound was rinsed with sterile saline. Saline-soaked dressings were then applied for up to 24 h. The preserved dermal bed was subsequently covered with temporary allografts or advanced dressings, to promote spontaneous re-epithelialization or to prepare it for grafting [9,11,12,16–19].

#### 2.3.2. Wound Coverage and Postoperative Care

After eschar removal, the exposed wound bed was reassessed to define the coverage strategy. Wound areas requiring autografting were first refreshed by additional brushing, which therefore always preceded autograft application.

Full-thickness burns were covered with split-thickness skin autografts (STSG) harvested from healthy donor sites. Grafted areas were dressed with paraffin gauze or 0.2% hyaluronic acid cream (Connettivina^®^; Fidia Farmaceutici S.p.A., Abano Terme, Italy) and immobilized for 4–5 days. The first graft assessment was performed one week after surgery, followed by gradual mobilization under clinical supervision (Supplementary Materials, Figure S1). Deep partial-thickness burns showing slow or incomplete spontaneous healing at repeated post-debridement evaluations were covered with additional skin grafts or allografts to avoid delayed healing (Supplementary Materials, Figure S2). Gradual mobilization of these areas started after 48 h of immobilization.

The first post-graft dressing change and allograft assessment were performed on postoperative day 3, followed by routine application of lipid-based topical formulations to support barrier function. Wounds with residual fibrinous pseudo-eschar were treated with paraffin gauze (Lomatuell H^®^; Lohmann & Rauscher GmbH, Neuwied, Germany), hyaluronic acid gel (Bionect^®^; Fidia Farmaceutici S.p.A., Abano Terme, Italy) or collagenase ointment (Noruxol^®^; Smith & Nephew, London, UK) until complete re-epithelialization.

In both groups, open healing wounds after autografting or allografting were treated on alternate days for 10 days with hyaluronic acid, lipid formulations or silver/hydrofiber dressings (Acticoat^®^, Smith & Nephew, London, UK; Aquacel®, ConvaTec, UK). Areas of hypergranulation were treated with short courses of corticosteroid ointment (Gentalyn Beta® or hydrocortisone) as clinically indicated.

In case of localized graft loss or healing failure, further autografting was performed until stable coverage was achieved (Supplementary Materials, Figures S1 and S2). Healing was documented photographically at every dressing change.

### 2.4. Rehabilitation Procedures

To minimize differences in rehabilitation delivery, all patients followed the same standardized physical and occupational therapy protocol, regardless of debridement method. Burn rehabilitation was organized in three consecutive phases (acute, surgical and restorative) [20]. Therapy started early and was coordinated with each patient’s debridement and wound coverage timeline (Supplementary Materials, Figures S1 and S2); active rehabilitation began as soon as the epidermal barrier was restored. The protocol included individualized physical and occupational therapy sessions five days per week, up to 60 min per session.

After complete re-epithelialization, interim low-pressure compression garments (12 mmHg) were worn throughout the day for up to 2 months to reduce dependent edema and preserve range of motion (ROM). At the 2-month follow-up, if the scar was flat or only slightly raised (VSS height score 0–2, ≤ 5 mm) without hyperpigmentation, interim compression was continued for a further 2–3 months and then discontinued after clinical review. If hypertrophic scarring developed (VSS height score 3, > 5 mm, with persistent hyperpigmentation), custom-made pressure garments (20–25 mmHg) were prescribed, combined with scar management techniques including custom splinting, ROM stretching exercises, scar massage and training in activities of daily living (ADLs) such as feeding, dressing and personal hygiene [21].

When required by functional deficits or scar contractures, rehabilitation continued after discharge from the Burn Unit, either as outpatient or as inpatient rehabilitation. Post-discharge programs were prescribed by a multidisciplinary team of PRM specialists and plastic surgeons, who regularly reassessed wound status, scar pliability and functional outcomes.

### 2.5. Outcome Measures

The primary endpoint was the need for post-discharge rehabilitation (outpatient or inpatient), analyzed as a binary outcome (proportion of patients referred to rehabilitation after discharge from the Burn Unit). Rehabilitation duration (days) was analyzed as a continuous variable, both in all patients (0 days for patients without rehabilitation) and in treated patients only. The hypothesis was that preserving viable dermis during acute debridement would improve wound healing and scar development, thereby reducing post-acute rehabilitation needs.

Secondary endpoints were:

- Wound management outcomes: need for and extent of allografting and autografting (% of wound area), and time to complete wound closure, defined as 100% epidermal restoration achieved by spontaneous re-epithelialization or split-thickness skin grafting [22].
- Scar quality, assessed with the 13-point Vancouver Scar Scale (VSS; vascularity 0–3, pigmentation 0–2, pliability 0–5, height 0–3) [23] and the Patient and Observer Scar Assessment Scale version 2.0 (POSAS) [24,25]. POSAS patient and observer scores were calculated as the mean of the six item scores (total score/6), giving a range of 1–10 (1 = normal skin; 10 = worst imaginable scar); the overall opinion item was not included.
- Burn-specific physical function, assessed with the validated Italian version of the Burn Specific Health Scale–Brief (BSHS-B) [26,27]. To focus on outcomes relevant to physical rehabilitation, only the nine physical-function items were analyzed, following Kvannli et al. [28]: simple abilities (bathing, dressing, getting in and out of a chair; 3 items), hand function (signing one’s name, eating with utensils, tying shoelaces, picking up coins, unlocking a door; 5 items) and ability to perform one’s job duties (1 item). Each item is scored from 0 (extreme difficulty) to 4 (no difficulty); item scores were summed to give a total of 0–36, with higher scores indicating better function. The psychosocial and burn-specific items of the BSHS-B were not analyzed.
- Type of pressure garments prescribed (standard or custom-made), as a marker of scar severity and complexity of care.
- Exploratory outcome: frequency and type of secondary reconstructive surgery within 12 months (scar excision with autografting for extensive or contracting scars; Z-plasty for linear bands or localized web contractures).

Scar, function and BSHS-B assessments were performed at admission (T0; BSHS-B only), at discharge from the Burn Unit (T1), and at 3 (T2), 6 (T3) and 12 months (T4) after injury.

### 2.6. Statistical Analysis

The original statistical analyses were performed by the study statistician using Stata/SE v14.2 (StataCorp LP, College Station, TX, USA). After verification and correction of the dataset, all analyses reported in this paper were re-run and extended in Python 3.13 using SciPy 1.18, statsmodels 0.15 and pingouin 0.7 (see Section 2.7). Normality of continuous variables was assessed with the Shapiro–Wilk test. Normally distributed variables are reported as mean ± standard deviation (SD), and non-normally distributed variables as median (interquartile range, IQR) and/or range; categorical variables are reported as number (%).

Between-group comparisons used Welch’s t-test for age, the Mann–Whitney U test for other continuous variables, Fisher’s exact test for 2 × 2 tables, and the Fisher–Freeman–Halton exact test (Monte Carlo estimate, 20,000 permutations) for burn depth categories.

The association between debridement modality and the primary endpoint was assessed with logistic regression, first unadjusted and then adjusted for age, burn depth (presence of a full-thickness component: mixed 2nd–3rd degree or 3rd degree) and %TBSA. Covariates were removed by backward stepwise selection (removal at p > 0.10), with treatment group always retained. Results are reported as odds ratios (OR) with 95% confidence intervals (CI); the significance of regression coefficients was assessed with the Wald test. The same approach was used for the prescription of custom-made pressure garments.

Longitudinal changes in VSS and POSAS (T1–T4) and BSHS-B (T0–T4) were analyzed with mixed-design repeated-measures ANOVA, with group as the between-subject factor and time as the within-subject factor; the group effect, time effect and group × time interaction are reported, with data summarized as mean ± SD at each time point. The Greenhouse–Geisser correction was applied for violations of sphericity. Patients with missing data were excluded from the corresponding model (complete-case analysis).

A sensitivity analysis excluding the patient with superficial partial-thickness burns was performed for the primary endpoint and the longitudinal outcomes. All tests were two-tailed, and p < 0.05 was considered statistically significant.

### 2.7. Use of Generative Artificial Intelligence

During the preparation of this manuscript, the authors used Claude (Anthropic; accessed October–November 2026) to (i) check the internal consistency of the dataset, which identified data-entry and alignment errors that were then corrected by the authors against the original clinical records; (ii) independently re-run the statistical analyses originally performed by the study statistician, after correction of the dataset, and perform additional analyses (group × time interactions, adjusted logistic regression models, the Fisher–Freeman–Halton test and the sensitivity analysis), by writing and executing Python code, from which all inferential and descriptive statistics reported in Tables 2–5 are derived; (iii) assist in revising and drafting the Abstract, Methods, Results and Discussion; and (iv) draw the flow diagram (Figure 1) and the graphical abstract from data provided by the authors. All study design, data collection and clinical interpretation were performed by the authors. The authors reviewed and verified all AI-generated output, including the statistical results against the source data, edited the text as needed, and take full responsibility for the content of this publication.

**Table 3.** Wound management and healing outcomes.

| **Characteristic** | **SOC (n = 30)** | **NXB (n = 44)** | ***p*-value** |
|---|---|---|---|
| Length of hospital stay, days, median (range) | 17 (8–98) | 22 (3–57) | 0.696<sup>b</sup> |
| Healing without skin grafting (topical treatment only), *n* (%) | 1 (3.3) | 1 (2.3) | > 0.999<sup>a</sup> |
| Allografted area, % of wound area, median (IQR) [range] | 12 (10–20) [0–45] | 15 (11.5–15) [7–45] | 0.539<sup>b</sup> |
| Patients autografted (after additional brushing), *n* (%) | 20 (66.7) | 18 (40.9) | 0.035<sup>a</sup> |
| Autografted area, % of wound area, median (IQR) [range] | 4 (0–8) [0–23] | 0 (0–1.6) [0–9] | < 0.001<sup>b</sup> |
| Time to complete wound closure post-debridement, days, median (range) | 15 (4–40) | 12.5 (2–45) | 0.351<sup>b</sup> |

<sup>a</sup> Fisher’s exact test; <sup>b</sup> Mann–Whitney U test.

**Table 4.**
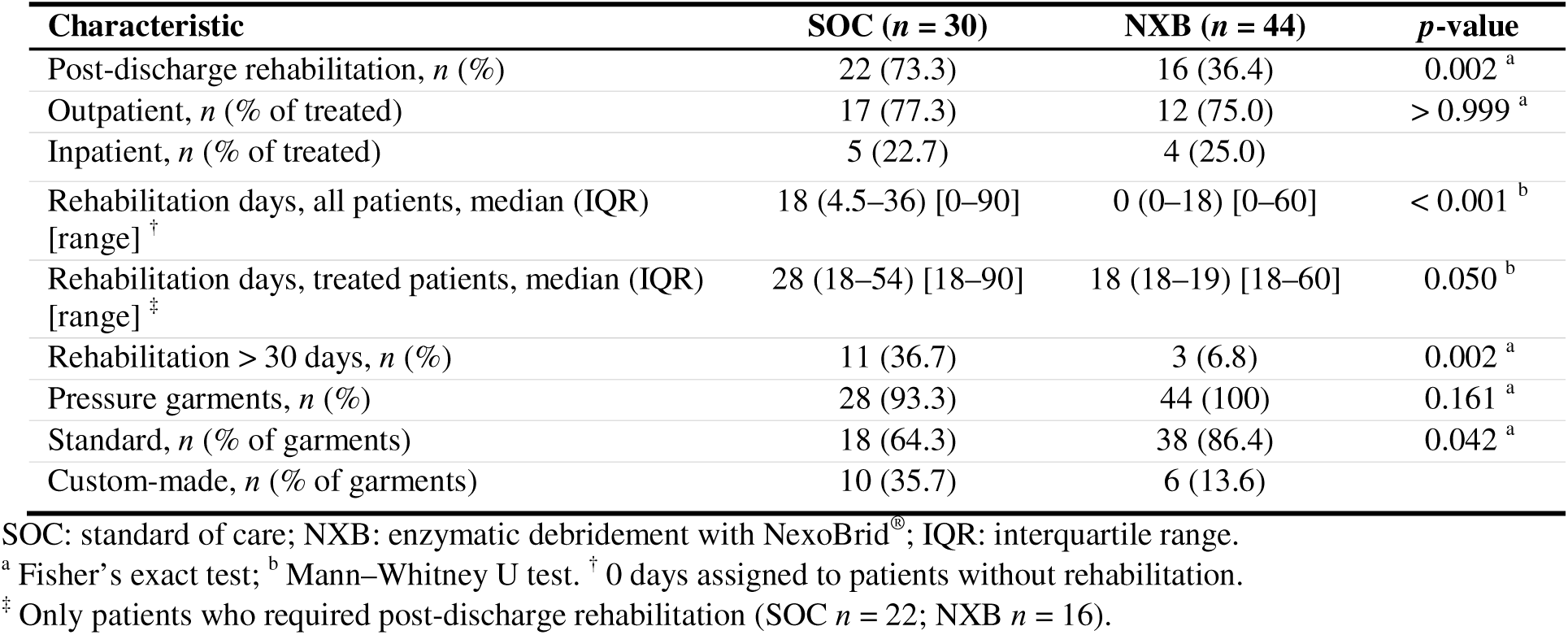
Rehabilitation management.

**Table 5.**
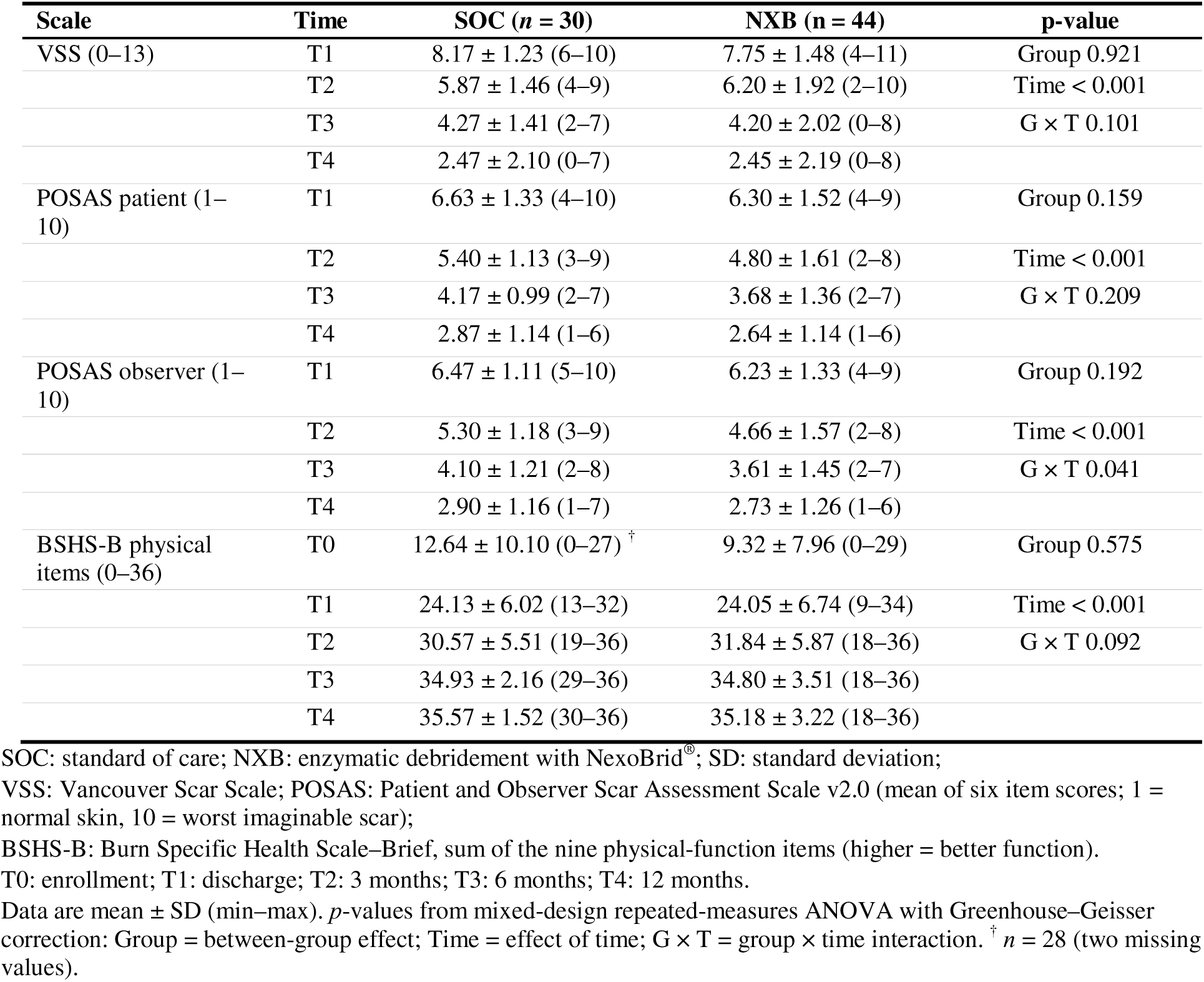
Scar assessment and burn-specific physical function.

| **Scale** | **Time** | **SOC (*n* = 30)** | **NXB (n = 44)** | **p-value** |
|---|---|---|---|---|
| VSS (0–13) | T1 | 8.17 ± 1.23 (6–10) | 7.75 ± 1.48 (4–11) | Group 0.921 |
|  | T2 | 5.87 ± 1.46 (4–9) | 6.20 ± 1.92 (2–10) | Time < 0.001 |
|  | T3 | 4.27 ± 1.41 (2–7) | 4.20 ± 2.02 (0–8) | G × T 0.101 |
|  | T4 | 2.47 ± 2.10 (0–7) | 2.45 ± 2.19 (0–8) |  |
| POSAS patient (1–10) | T1 | 6.63 ± 1.33 (4–10) | 6.30 ± 1.52 (4–9) | Group 0.159 |
|  | T2 | 5.40 ± 1.13 (3–9) | 4.80 ± 1.61 (2–8) | Time < 0.001 |
|  | T3 | 4.17 ± 0.99 (2–7) | 3.68 ± 1.36 (2–7) | G × T 0.209 |
|  | T4 | 2.87 ± 1.14 (1–6) | 2.64 ± 1.14 (1–6) |  |
| POSAS observer (1–10) | T1 | 6.47 ± 1.11 (5–10) | 6.23 ± 1.33 (4–9) | Group 0.192 |
|  | T2 | 5.30 ± 1.18 (3–9) | 4.66 ± 1.57 (2–8) | Time < 0.001 |
|  | T3 | 4.10 ± 1.21 (2–8) | 3.61 ± 1.45 (2–7) | G × T 0.041 |
|  | T4 | 2.90 ± 1.16 (1–7) | 2.73 ± 1.26 (1–6) |  |
| BSHS-B physical items (0–36) | T0 | 12.64 ± 10.10 (0–27)<sup>†</sup> | 9.32 ± 7.96 (0–29) | Group 0.575 |
|  | T1 | 24.13 ± 6.02 (13–32) | 24.05 ± 6.74 (9–34) | Time < 0.001 |
|  | T2 | 30.57 ± 5.51 (19–36) | 31.84 ± 5.87 (18–36) | G × T 0.092 |
|  | T3 | 34.93 ± 2.16 (29–36) | 34.80 ± 3.51 (18–36) |  |
|  | T4 | 35.57 ± 1.52 (30–36) | 35.18 ± 3.22 (18–36) |  |

SOC: standard of care; NXB: enzymatic debridement with NexoBrid<sup>®</sup>; SD: standard deviation;
VSS: Vancouver Scar Scale; POSAS: Patient and Observer Scar Assessment Scale v2.0 (mean of six item scores; 1 = normal skin, 10 = worst imaginable scar);
BSHS-B: Burn Specific Health Scale–Brief, sum of the nine physical-function items (higher = better function).
T0: enrollment; T1: discharge; T2: 3 months; T3: 6 months; T4: 12 months.
Data are mean ± SD (min–max). *p*-values from mixed-design repeated-measures ANOVA with Greenhouse–Geisser correction: Group = between-group effect; Time = effect of time; G × T = group × time interaction. <sup>†</sup> *n* = 28 (two missing values).

## 3. Results

### 3.1. Study Population

Of 180 patients screened, 74 met the eligibility criteria and were included (SOC, *n* = 30; NXB*, n* = 44) (Figure 1). Baseline characteristics are reported in Table 2. Sex distribution and %TBSA were similar between groups, whereas patients in the NXB group were older (mean age 52.6 vs. 44.1 years; *p* = 0.038). The distribution of burn depth also differed (*p* = 0.041): deep partial-thickness burns predominated in the NXB group (56.8% vs. 36.7%), whereas the SOC group included three patients with a superficial dermal component and one with full-thickness burns. In the NXB group, 35 patients (79.5%) were debrided within 24 h of admission and 9 (20.5%) on day 2; one patient with 15% TBSA required a second application for an additional 15% TBSA. In the SOC group, surgical debridement was performed on day 1 in one patient, on day 3 in 10 and on day 4 in 19. One SOC patient with superficial partial-thickness burns of functionally sensitive areas was included by clinical decision; excluding this patient did not change the results (primary endpoint: adjusted OR 0.16, 95% CI 0.05–0.52; *p* = 0.002; POSAS observer group × time interaction: *p* = 0.042).

### 3.2. Wound Management and Healing Outcomes

Wound management outcomes are summarized in Table 3. One patient per group healed with topical treatment only, without grafting. The allografted area was similar between groups (median 15% vs. 12% of the wound area; *p* = 0.539). Fewer NXB patients required additional brushing followed by autografting (18/44, 40.9% vs. 20/30, 66.7%; *p* = 0.035), and the autografted area was significantly smaller in the NXB group (median 0% [IQR 0–1.6] vs. 4% [IQR 0–8] of the wound area; *p* < 0.001). Among autografted patients only, the grafted area was 1.9% (IQR 1.1–2.5) vs. 6.5% (IQR 4.0–10.0) (*p* < 0.001). No compartment syndrome occurred in the NXB group, whereas one SOC patient required an upper-limb fasciotomy. Time to complete wound closure after debridement (median 12.5 vs. 15 days; *p* = 0.351) and length of hospital stay (*p* = 0.696) did not differ between groups.

### 3.3. Rehabilitation (Primary Endpoint)

Post-discharge rehabilitation was required by 16/44 NXB patients (36.4%) and by 22/30 SOC patients (73.3%; *p* = 0.002) (Table 4). In unadjusted logistic regression, NXB was associated with lower odds of requiring rehabilitation (OR 0.21, 95% CI 0.08–0.57; *p* = 0.002). In the final multivariable model obtained by backward stepwise selection, NXB remained independently associated with lower odds of rehabilitation (adjusted OR 0.18, 95% CI 0.06–0.57; *p* = 0.003), while burns with a full-thickness component were associated with higher odds (OR 7.42, 95% CI 2.41–22.86; *p* < 0.001). Age and %TBSA were not retained in the final model; however, the association between NXB and lower odds of rehabilitation was confirmed in the full model including age, burn depth and %TBSA (OR 0.21, 95% CI 0.06–0.69; *p* = 0.011). Among patients requiring rehabilitation, the setting did not differ between groups (outpatient 75.0% vs. 77.3%; *p* > 0.999). Considering all patients, total rehabilitation duration was shorter in the NXB group (median 0 [IQR 0–18] vs. 18 [IQR 4.5–36] days; *p* < 0.001). Among treated patients only, the difference did not reach statistical significance (median 18 [IQR 18–19] vs. 28 [IQR 18–54] days; *p* = 0.050). Rehabilitation lasting more than 30 days was less frequent in the NXB group (3/44, 6.8% vs. 11/30, 36.7%; *p* = 0.002). Pressure garments were prescribed to all NXB patients and to 28/30 SOC patients. Custom-made garments, indicated for hypertrophic scarring, were prescribed less often in the NXB group (13.6% vs. 35.7%; *p* = 0.042; unadjusted OR 0.28, 95% CI 0.09–0.90; *p* = 0.033). This difference was not significant after adjustment for age, burn depth and %TBSA (OR 0.36, 95% CI 0.10–1.24; *p* = 0.104).

### 3.4. Scar Outcomes and Physical Function

Scar quality improved significantly over time in both groups on the VSS, POSAS patient and POSAS observer scales (all *p* < 0.001), with no significant overall difference between groups (*p* = 0.921, 0.159 and 0.192, respectively) (Table 5). For the POSAS observer scale, a significant group × time interaction was found (*p* = 0.041): scores decreased faster in the NXB group, being lower at 3 and 6 months, and the two groups converged by 12 months (2.73 vs. 2.90). No significant interaction was found for VSS (*p* = 0.101) or POSAS patient (*p* = 0.209). BSHS-B physical function scores improved significantly from enrollment to 12 months in both groups (*p* < 0.001), with no difference between groups (*p* = 0.575) and no significant interaction (*p* = 0.092). At 12 months, mean scores in both groups (SOC 35.6; NXB 35.2) were close to the normative values reported for the non-burned population [28].

### 3.5. Secondary Reconstructive Surgery

During follow-up, secondary scar surgery was required in 10/30 SOC patients (33.3%) and in 3/44 NXB patients (6.8%; *p* = 0.005, Fisher’s exact test). Scar excision with contracture release and autologous skin grafting for hypertrophic, contracted scars at 9–12 months was performed only in the SOC group (*n* = 4; *p* = 0.024). Less invasive Z-plasty release of linear scar contractures was performed in six SOC and three NXB patients.

## 4. Discussion

The ultimate goal of burn care extends beyond wound closure to the restoration of function and scar quality, while minimizing treatment-related morbidity, additional surgical trauma and healthcare resource use. Although numerous studies have demonstrated the clinical advantages of selective enzymatic debridement during the acute phase [9,12,16,17], its impact on the subsequent rehabilitation pathway has received little attention. This study therefore investigated whether the initial debridement strategy influences rehabilitation needs and long-term outcomes in patients with deep partial-thickness and full-thickness burns. All patients received the same wound care and rehabilitation protocol after debridement. The groups were not randomized and differed at baseline in age and burn depth; these differences were accounted for in the multivariable analysis.

The main finding was that patients treated with NexoBrid^®^ were about half as likely to require post-discharge rehabilitation as those treated with surgical debridement (36.4% vs. 73.3%). This association persisted after adjustment for burn depth, the strongest predictor of rehabilitation need in our cohort (adjusted OR 0.18), and was confirmed in the full model including age and %TBSA and in a sensitivity analysis. Rehabilitation programs lasting more than 30 days were also less frequent after enzymatic debridement (6.8% vs. 36.7% of patients), whereas the duration of rehabilitation among treated patients only showed a trend that did not reach statistical significance. The setting of rehabilitation (outpatient vs. inpatient) did not differ between groups.

Two aspects are particularly relevant during the acute phase of burn injury: accurate assessment of burn depth and effective eschar removal with preservation of viable tissue. Initial clinical assessment of burn depth determines the wound management strategy, but it can be difficult because opaque eschar may obscure the underlying wound bed; even in experienced hands, its accuracy may be below 75% [22]. In our study, burn depth was assessed in both groups by the same physician, to reduce inter-observer variability. Conventional tangential excision removes necrotic tissue according to the surgeon’s visual assessment of tissue viability [29]. Although effective, it may remove viable dermis capable of spontaneous re-epithelialization and is associated with blood and heat loss and the need for general anesthesia. Dermabrasion and hydrosurgery (Versajet^®^) may be more selective, but still depend on the surgeon’s visual assessment of the wound bed. In contrast, NexoBrid^®^ has been shown to remove burn eschar selectively, exposing a clean, viable wound bed and potentially preserving tissue capable of spontaneous healing [9,12,16,17].

Early rehabilitation is a cornerstone of modern burn care, because preservation of joint mobility, prevention of contractures and optimization of scar maturation directly influence long-term function and quality of life [1,3,20,30,31]. In our study, the rehabilitation protocol was the same in both groups; the frequency, intensity and duration of sessions were tailored to each patient’s needs, with continuity from the inpatient to the outpatient setting [32]. The differences observed during follow-up are therefore unlikely to reflect systematic differences in rehabilitation management and may be related, at least in part, to the initial debridement strategy.

The selective action of NexoBrid^®^ is consistent with the lower surgical burden observed in the NXB group. Fewer NXB patients required additional brushing followed by autografting (40.9% vs. 66.7%), and the autografted area was significantly smaller (median 0% vs. 4% of the wound area; 1.9% vs. 6.5% among grafted patients). Less extensive grafting means fewer and smaller donor sites, less graft-related immobilization and fewer areas at risk of hypertrophic scarring and contracture, which may explain, at least in part, the lower rehabilitation needs. Time to complete wound closure did not differ between groups. In the European phase 3 trial, wound closure took longer after enzymatic debridement than after standard care [9], whereas the more recent DETECT trial demonstrated non-inferiority of NexoBrid^®^ [33] and a recent meta-analysis found no significant difference [34]. Our findings are consistent with these later data; however, our sample size may have been insufficient to detect a clinically relevant difference.

Scar outcomes improved substantially over the first year in both groups, with no overall between-group differences on the VSS, POSAS patient and POSAS observer scales. However, a significant group × time interaction was found for the POSAS observer scale: scar scores decreased faster in the NXB group, with lower values at 3 and 6 months, and the two groups converged by 12 months. This suggests earlier scar maturation after enzymatic debridement, with a similar final result.

Scar management is another key component of the rehabilitation pathway. Pressure garments are widely used in burn rehabilitation to reduce scar hypertrophy, relieve pruritus and pain, improve scar pliability and help prevent contractures and the associated loss of joint mobility [35]. In our protocol, garments were worn during the day as soon as the wound was closed and able to tolerate pressure, and were continued until scar maturation (Section 2.4). Custom-made garments, reserved for hypertrophic scarring, were prescribed less often in the NXB group (13.6% vs. 35.7%), although this difference was not significant after adjustment for age, burn depth and %TBSA. Because custom-made garments (61% nylon, 39% Lycra) cost approximately 50% more than interim garments (81% nylon, 19% spandex), this difference may have economic implications that deserve formal evaluation.

Burn-specific physical function, measured with the nine physical items of the BSHS-B, improved markedly from admission to 12 months in both groups, without between-group differences. At one year, mean scores in both groups were close to the normative values reported for the non-burned population [28], indicating near-complete recovery of basic physical function regardless of the debridement technique. Taken together with the lower rehabilitation needs, this suggests that NXB patients achieved a comparable functional result with a lighter rehabilitation pathway.

In an exploratory analysis, secondary scar surgery during the first year was less frequent in the NXB group (6.8% vs. 33.3%). Reconstructive procedures in the NXB group were limited to Z-plasty release of linear contractures, whereas scar excision with contracture release and skin grafting was required only in SOC patients. Although these numbers are small, they are consistent with the hypothesis that preserving viable dermis during the acute phase improves long-term scar quality and reduces the need for extensive late reconstructive surgery.

Overall, these findings suggest that the choice of acute debridement technique may have consequences beyond the initial wound-care phase. By preserving viable tissue, reducing grafting and donor-site harvesting and lowering the subsequent burden of scar management, selective enzymatic debridement may support a more efficient rehabilitation pathway. The potential reductions in rehabilitation needs, surgical procedures and custom-made garment use also have implications for healthcare resources, which should be assessed in formal cost-effectiveness studies.

This study has several limitations. First, it was a single-center retrospective study with a relatively small sample, which limits generalizability and the power for secondary outcomes and subgroup analyses (e.g., by anatomical site); secondary outcomes should therefore be considered exploratory. Second, treatment allocation was not randomized but depended on the surgeon’s clinical judgment, which may have introduced selection bias. The groups differed in age and burn depth; although these factors were included in the multivariable analysis, residual confounding by unmeasured variables cannot be excluded. Third, the decision to refer patients to post-discharge rehabilitation was made by clinicians who were aware of the treatment received. Fourth, burn depth was assessed clinically; laser Doppler imaging, which provides useful additional information on burn depth [36], was not available at our institution. Fifth, only the physical-function items of the BSHS-B were analyzed, so psychosocial aspects and health-related quality of life were not assessed; future prospective studies should include the full questionnaire. Finally, follow-up was limited to one year, and longer follow-up would be needed to evaluate late reconstructive surgery and scar management requirements.

## 5. Conclusions

In this retrospective cohort, early selective enzymatic debridement with NexoBrid^®^ in deep partial-thickness and full-thickness burns was associated with a lower need for post-discharge rehabilitation than standard surgical debridement, together with a reduced need for autografting and for secondary reconstructive surgery. Long-term wound closure, scar quality and burn-specific physical function were comparable between groups. These findings suggest that the benefits of selective enzymatic debridement may extend beyond acute wound care to the subsequent rehabilitation pathway. Larger prospective, preferably randomized, studies with longer follow-up and economic evaluation are needed to confirm these results.

## Supplementary Materials

Figure S1: Postoperative management pathway following autologous split-thickness skin grafting (STSG); Figure S2: Postoperative wound-healing and scar-management pathway following allograft treatment. Both figures are provided at the end of this document.

## Author Contributions

Conceptualization, D.D.C. and P.S.; methodology, D.D.C.; software, M.N.; validation, D.D.C., P.S., V.M., M.N., A.C.; formal analysis, D.D.C., M.N., A.C.; investigation, P.S., V.M.; data curation, D.D.C., P.S., V.M., M.N., A.C.; writing—original draft preparation, D.D.C.; writing—review and editing, D.D.C.; visualization, D.D.C.; supervision, P.S., A.C. All authors have read and agreed to the published version of the manuscript.

## Institutional Review Board Statement

The study was conducted in accordance with the Declaration of Helsinki. The study was notified as a retrospective, single-center observational study to the Ethics Committee Milano Area 3 (ASST Grande Ospedale Metropolitano Niguarda, Milan, Italy), which acknowledged it without objection in its session of 30 May 2019 (communication dated 12 July 2019).

## Informed Consent Statement

All patients gave written informed consent to the treatment received (enzymatic or surgical debridement). Specific consent for this retrospective analysis was waived, because the study used only anonymized data collected during routine clinical care and involved no additional intervention or contact with patients. The study was notified to the Ethics Committee Milano Area 3, which acknowledged it without objection (see Institutional Review Board Statement).

## Data Availability Statement

The corresponding author can provide the data upon reasonable request. The data are not publicly available due to privacy restrictions.

## Acknowledgments

The authors thank Maruska C. Nizzi for the language editing of the manuscript.

## Abbreviations

The following abbreviations are used in this manuscript: ADL, activities of daily living;

BSHS-B: Burn Specific Health Scale–Brief
CI: confidence interval;
IQR: interquartile range;
NXB: enzymatic debridement with NexoBrid®
OR: odds ratio;
POSAS: Patient and Observer Scar Assessment Scale
PRM: Physical and Rehabilitation Medicine;
ROM: range of motion
SD: standard deviation
SOC: standard of care;
STSG: split-thickness skin graft
TBSA: total body surface area
VSS: Vancouver Scar Scale.

## Supplementary Materials

**Figure S1.**
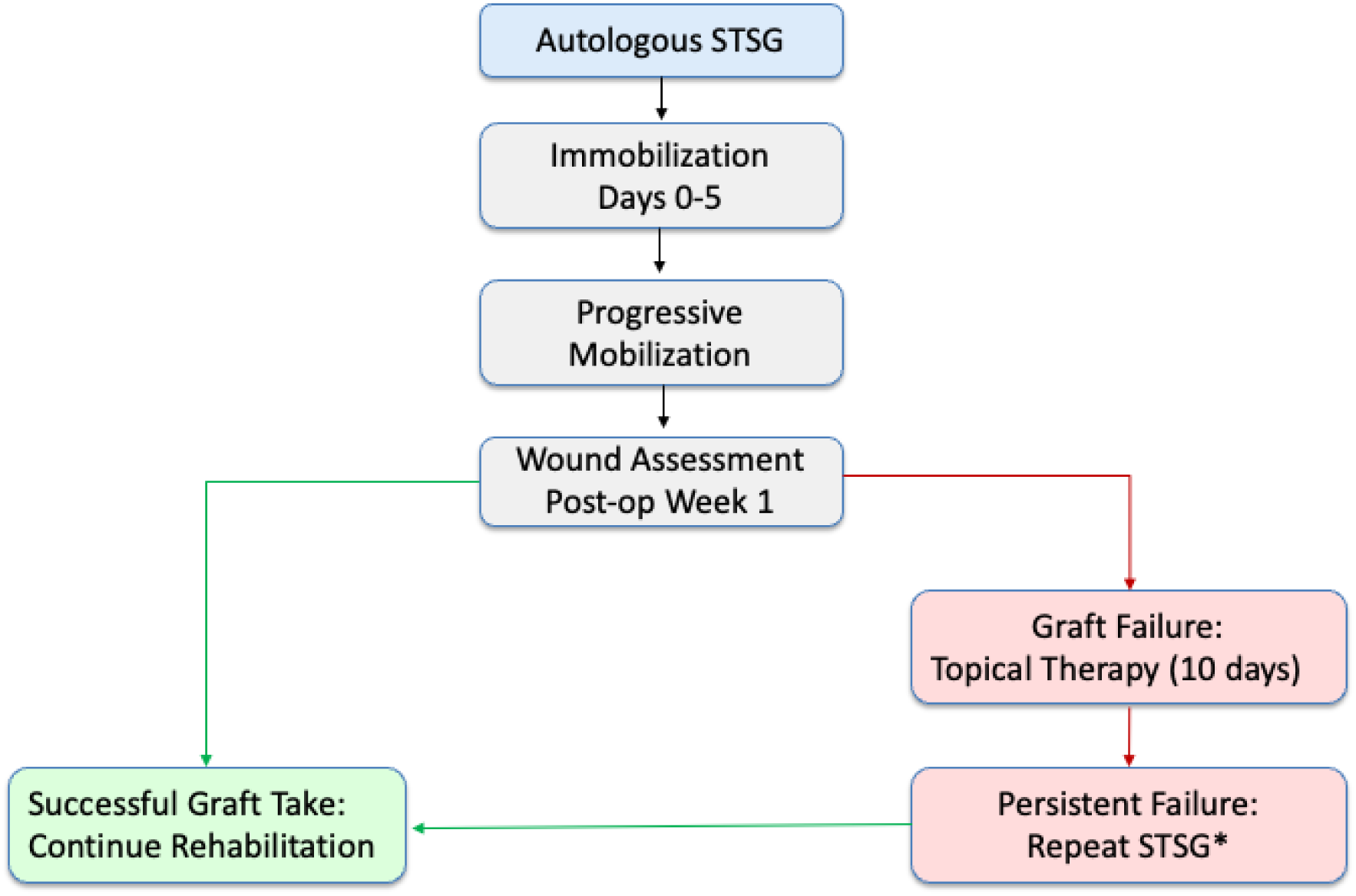
Postoperative management pathway following autologous split-thickness skin grafting (STSG). Patients underwent immobilization for 5 days followed by progressive mobilization. Wound assessment was performed 1 week postoperatively. Successful graft take allowed continuation of rehabilitation, whereas graft failure was initially managed with topical treatment for 10 days. *Persistent wound-healing failure required repeat autologous grafting.

**Figure S2.**
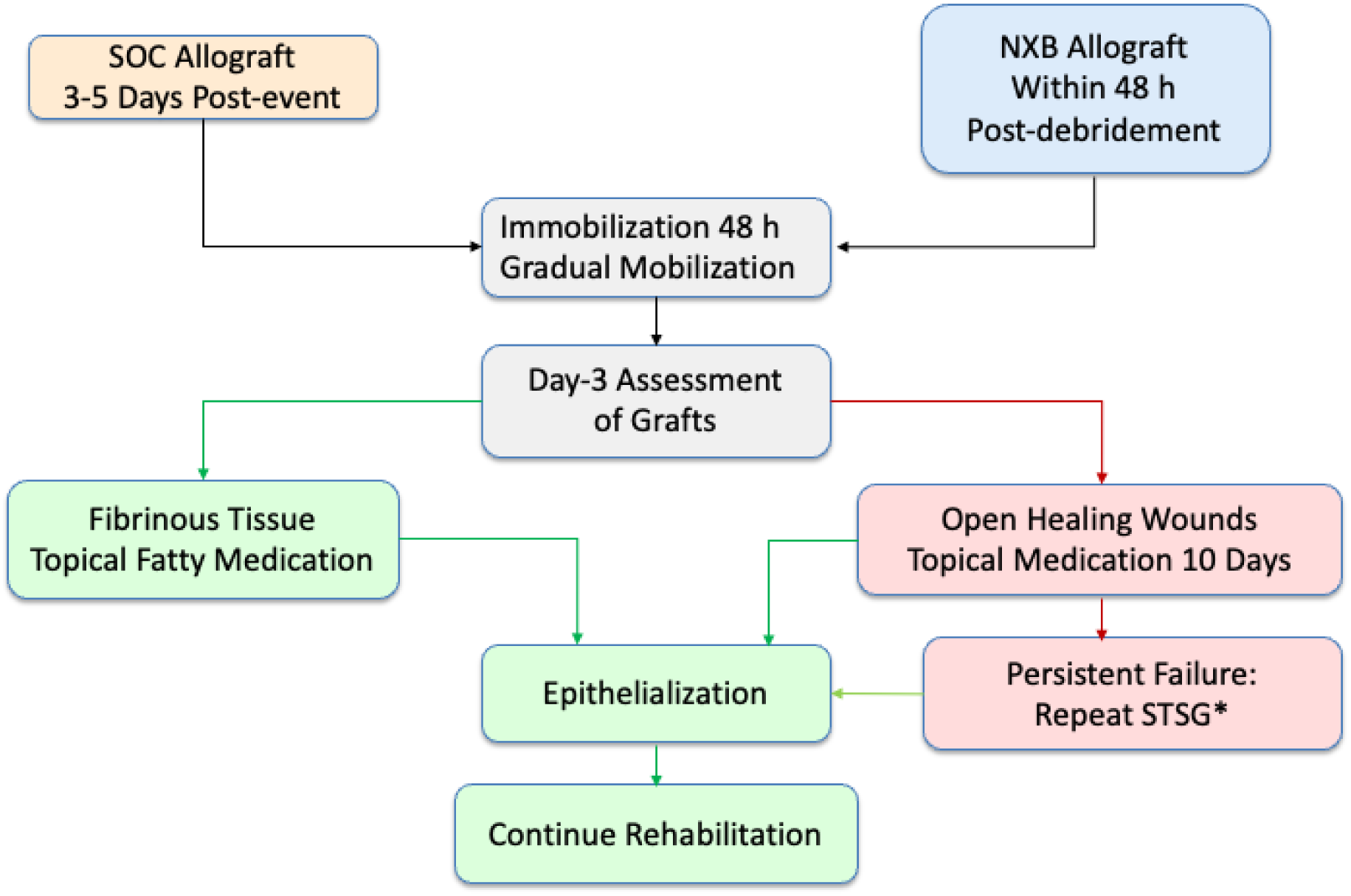
Postoperative wound-healing and scar-management pathway following allograft treatment. Patients received either standard-of-care allograft or grafting. After a 48-hour immobilization period and assessment on postoperative day 3, wound management was tailored according to clinical findings until epithelialization and rehabilitation progression were achieved. *Repeat STSG procedures were performed until successful graft take was achieved.

